# Epiflow: Human–Artificial Intelligence Collaboration for Observational Study Design and Analysis

**DOI:** 10.64898/2026.12.22.26371120

**Authors:** June Lee, Muhammad Hussain, Gang Hyoung Lee, Seong Ho Cho, Jae Hyun Ban, Chungsoo Kim, Sung Kweon Cho, Yeong Chan Lee

## Abstract

**Purpose:** In epidemiological cohort research, variable selection from large datasets and statistical analysis are labour-intensive and time-consuming for human researchers. We developed and evaluated Epiflow, a human–artificial intelligence (AI) collaborative framework designed to support the cohort study workflow.

**Methods:** Epiflow comprises four modules—Study Designer, Variable Searcher (hybrid retriever), Checklist Generator, and R-Coder—powered by Claude Sonnet 4.5 and coordinated through human-in-the-loop (HITL) review. Using UK Biobank metadata, it generates a research protocol, a Strengthening the Reporting of Observational Studies in Epidemiology (STROBE) checklist, and executable R scripts. We evaluated reproducibility across 55 published UK Biobank studies, retrieval accuracy in an ablation study, agreement with three human researchers in seven studies, and STROBE item completion with and without standardised HITL feedback.

**Results:** Epiflow-derived hazard ratios correlated strongly with published estimates (306 estimates; Pearson’s r = 0.825). The hybrid retriever achieved a top-1 accuracy of 78.8%, compared with 62.6% for vector-based retrieval alone. Epiflow’s mean absolute error (0.086) was comparable to that of human researchers (0.084; p = 0.540). With standardised HITL feedback, mean STROBE item completion increased from 73.6% to 85.5% (Claude Sonnet 4.5 evaluator) and from 49.4% to 63.9% (GPT-5.5 evaluator).

**Conclusions:** Epiflow can serve as an AI copilot that supports cohort study design and analysis while keeping researchers in control of key methodological decisions. Prospective user studies are needed to quantify its effect on researcher workload in real-world settings.

## Introduction

Cohort studies, a type of observational study that follows a specific population over time, provide epidemiological evidence of the association between an exposure and outcome [1, 2]. They are typically conducted sequentially and encompass hypothesis formulation, literature review, variable exploration within large cohort datasets, and subsequent code writing and analysis [3, 4]. Recently, nationwide cohort studies have been performed with various clinical variables obtained using diverse modalities, including questionnaires, interviews, genomic data, physical measurements, accelerometer values, and linked electronic health records, that are stored in large-scale databases [5, 6]. Notably, identifying appropriate variables and formulating clinically valid operational definitions within such large and complex datasets remains a time-consuming, labour-intensive, and largely manual task that slows epidemiological research [7].

Building on advances in large language models (LLMs) and their reasoning techniques [8, 9], artificial intelligence (AI) agents capable of independently utilising tools to address complex problems have been increasingly applied across scientific domains [10–12], including automated literature review generation [13] and virtual experiment design [14]. Beyond the mechanical automation of research workflows, AI is increasingly evolving into a co-scientist that collaborates with human researchers, supporting the efficient execution of complex research tasks through human–AI interaction rather than replacing human expertise [15]. Accordingly, researchers have proposed a range of AI agents centred on human–AI collaboration [14–17].

Although autonomous research systems can generate and test hypotheses across various scientific domains [15, 17], the application of AI agents, particularly those based on human–AI collaboration, to epidemiological research remains largely unexplored. Two specific challenges hinder such applications. First, although advanced retrieval-augmented generation and self-reflection techniques have been introduced to mitigate hallucinations, their accuracy in identifying hypothesis-relevant clinical variables in cohort datasets remains uncertain. This uncertainty arises because current LLMs have limited domain knowledge of the complex, clinically nuanced variable structures of cohort datasets [7]. Second, cohort studies require adherence to the Strengthening the Reporting of Observational Studies in Epidemiology (STROBE) guidelines [18] and the ability to statistically analyse the dataset while considering the researcher’s intent and domain-specific context.

To overcome these challenges, we developed Epiflow, a human–AI collaborative framework that integrates human researchers’ domain knowledge with the reasoning capabilities of LLMs to support the pipeline of epidemiological research, from hypothesis formulation to analysis code generation. Inspired by the ‘scientist-in-the-loop’ mechanism, in Epiflow, human researchers propose a research hypothesis in natural language, oversee each pipeline output, and provide feedback to iteratively refine the quality of the research design [15]. Epiflow addresses each of these challenges with dedicated modules. For variable selection, a hybrid retriever combines vector-based semantic search over UK Biobank (UKB) metadata with an LLM-based re-ranker to improve the accuracy and clinical relevance of the selected variables. For reporting and analysis, a Checklist Generator evaluates the generated study protocol against STROBE items and returns item-level feedback, and an R-Coder generates executable R scripts that implement the researcher-confirmed operational definitions. We evaluated Epiflow from four perspectives: reproducibility across 55 published UKB studies, retrieval accuracy of the hybrid retriever, agreement with human researchers, and the effect of human-in-the-loop (HITL) feedback on STROBE-aligned reporting.

## Methods

Epiflow is a modular agentic framework comprising four modules – Study Designer, Variable Searcher, Checklist Generator, and R-Coder – that collaborates with researchers through a dedicated Reviewer module implementing HITL review **(Fig. 1a)**. Given a research hypothesis in natural language, the Study Designer first drafts the title, background, and objectives, and then determines the study design and eligibility criteria **(Planning and Study design, Fig. 1b)**. The Variable Searcher then restructures the protocol into Population, Exposure, Confounder, and Outcome (PECO) elements and identifies candidate variables for the exposure, outcome, and confounders from UKB metadata stored in an external database, using a hybrid retriever **(see Hybrid retriever)**. Through iterative interaction, researchers confirm the final variables and specify their operational definitions, which are returned to the Study Designer **(Variable Selection)**. The Study Designer then drafts the bias management and statistical strategy based on the selected variables **(Bias Management and Statistical Strategy)**. At each step before output generation, the Reviewer module regenerates or approves outputs based on researcher feedback, and the workflow proceeds to the next step only after researcher confirmation. Once the protocol is finalised, the Checklist Generator produces a STROBE-compliant checklist and the R-Coder generates a runnable R script **(Output Generation)**. Each step is guided by step-specific structured prompts incorporating the methodological requirements of epidemiological cohort research (**Supplementary Note 1, Online Resource 1**).

**Fig. 1.**
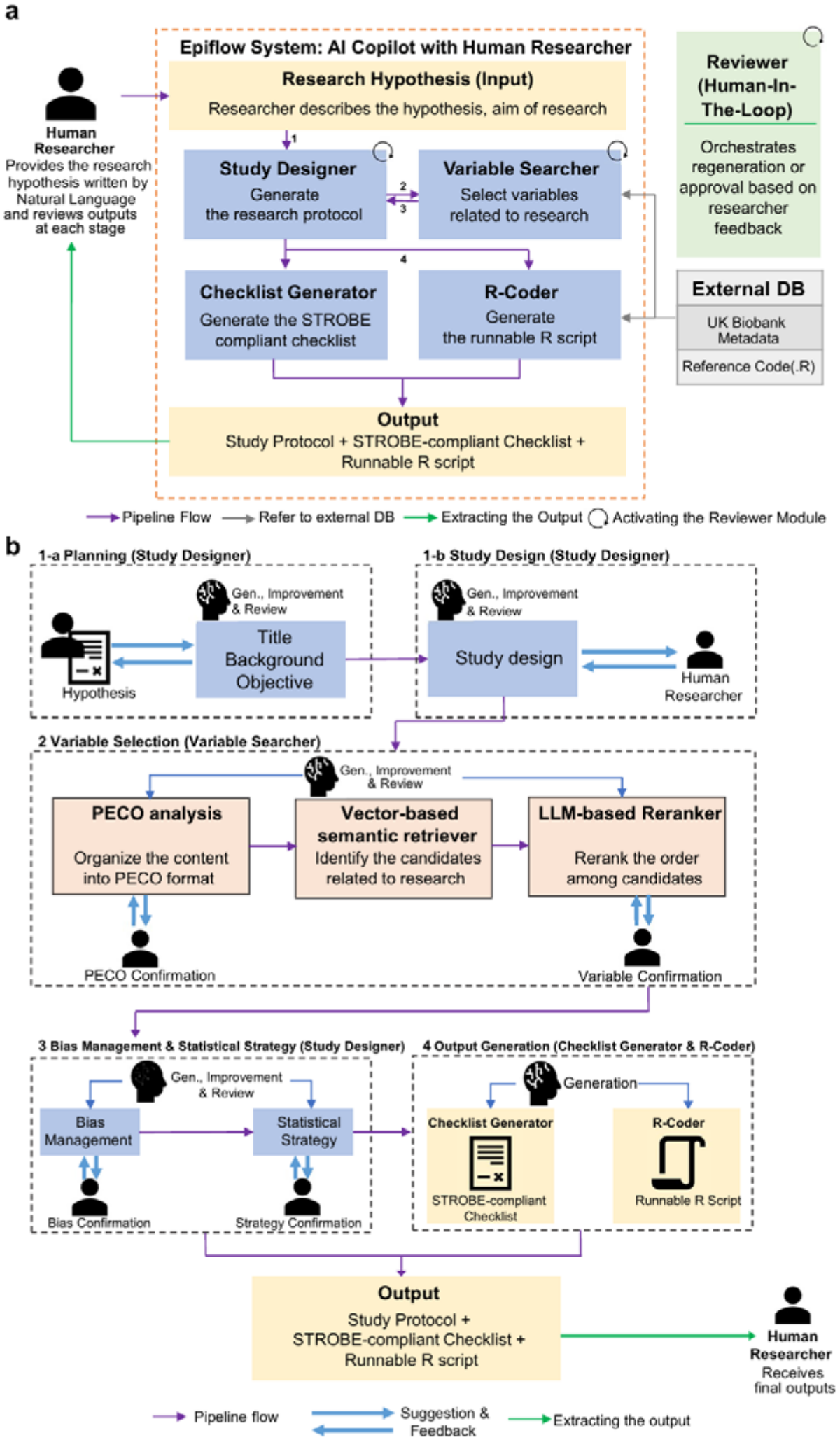
Epiflow system design and sequential research workflow. **(a)** System architecture and its interaction paradigm with the human researcher. Epiflow comprises four specialised modules – Study Designer, Variable Searcher, Checklist Generator, and R-Coder – of which the first two undergo iterative refinement with the researcher via a Reviewer module. (b) The five-stage sequential workflow. The pipeline proceeds through five sequential stages – Planning, Study Design, Variable Selection, Bias Management & Statistical Strategy, and Output Generation – each gated by human-in-the-loop confirmation except the final stage. The pipeline culminates in delivery of the study protocol, STROBE-compliant checklist, and runnable R script to the researcher

### Hybrid retriever

To improve the accuracy and clinical relevance of selected variables, we developed the hybrid retriever, a two-stage retrieval architecture comprising a semantic search grounded in UKB metadata and an LLM-powered re-ranker. Keywords derived from the PECO analysis and metadata field descriptions were embedded into a 4,096-dimensional space using SFR-Embedding-Mistral [19], a dense embedding model optimised for text retrieval tasks, and L2-normalised, such that the inner product corresponded to cosine similarity **(Supplementary Methods 1, Online Resource 2)**. For each keyword, the semantic search retrieved the top 15 candidate variables for confounders and the top 10 for the other PECO elements from a flat inner-product index built with the FAISS library (version 1.12.0) [20], and candidates across keywords were merged and deduplicated. The LLM-powered re-ranker (Claude Sonnet 4.5) then reorders the list of candidate variables based on their relevance to the research context and provides the top five variables to the researcher.

### Checklist Generator

Although STROBE was designed for reporting completed studies [18], the Checklist Generator applies it as the item level to research protocols before analysis to support their transparency and reporting quality.

The Checklist Generator evaluated 12 of the total 22 STROBE items; the remaining 10 items require either post-analysis data or are completed at the manuscript writing stage (**Supplementary Table 1, Online Resource 3**). Based on the STROBE Explanation and Elaboration (E&E), each item was classified into one of three categories: Completed (criterion fully met), In Progress (partially described but criterion not fully met), and Missing (entirely absent) [21]. The Checklist Generator was instructed to evaluate only explicitly stated content without inferring unstated information and to classify each item solely based on the provided classification criteria (**Supplementary Note 2**). Following the evaluation, the Checklist Generator produced a structured checklist comprising the item-level status, recommended actions that describe the protocol-level improvements required to satisfy any unmet criteria, and an evaluation rationale. Predefined item-level guidance derived from the STROBE E&E was programmatically inserted after each LLM call. An example of a checklist generated by Epiflow is presented in **Supplementary Table 2**.

### Reproducibility across 55 published studies

We designed a comparative experiment using published UKB studies as the ground truth. The studies were selected using a systematic screening process, as illustrated in the PRISMA-style flow diagram (**Supplementary Fig. 1, Online Resource 4**). Of the 1,051 eligible UKB studies published between 2021 and 2025, 55 (approximately 5%) were randomly selected as the final validation dataset. Because epidemiological studies using Cox regression typically report a series of null, minimally adjusted, and maximally adjusted models, we prioritised the null or minimally adjusted model (age and sex only) for comparison. When the reference study did not report a null or minimally adjusted model, Epiflow selected up to five covariates from the reported model to construct the closest possible approximation for comparison. For each study, the R-Coder generated an executable R script, which was reviewed and executed by one author in a local environment, and the resulting hazard ratios (HRs) were compared with the reference HRs. Only execution errors were corrected; no covariates were added beyond those selected by Epiflow.

Because the covariates available in UKB and their operational definitions did not always correspond to those reported in the reference studies, we defined covariate concordance levels for each reproduced analysis with two categories: Concordant, defined as cases in which the covariates used in Epiflow could be matched to those reported in the reference study, and Discordant, defined as cases in which the reference covariates were not directly available or mappable in the UKB dataset used for Epiflow. Concordance was determined by prioritising UKB Field ID matching; where Field IDs were not reported in the reference study, variable names were matched instead. Concordance levels were assigned independently by three authors, and disagreements were resolved by discussion.

### Retrieval accuracy

To evaluate the hybrid retriever, we constructed a benchmark dataset from 20 studies randomly selected from the 55 reproduced studies, comprising 222 query–ground truth pairs. Each pair consisted of three elements: (1) Query, a variable name reported in the reference study; (2) Ground Truth, the UKB Field ID corresponding to the query variable; and (3) Context, a contextual sentence describing the operational definition of the query variable (**Supplementary Table 3**). Ground-truth Field IDs were independently mapped by two authors, and discrepancies were resolved by a third author. We compared three retrieval modes: (1) vector-based semantic retriever, which used only the semantic search over UKB metadata; (2) a parametric knowledge retriever, in which the LLM recommended variables from its internal knowledge without access to UKB metadata; and (3) the hybrid retriever, in which candidates from the vector-based semantic retriever were re-ranked by the LLM. Both the parametric knowledge retriever and the hybrid retriever were each evaluated with three LLMs (Claude Sonnet 4.5, Claude Haiku 4.5, and GPT-5). Retrieval performance was assessed as top-1 and top-3 accuracy, which correspond to capped Recall@1 and Recall@3 [22] (Supplementary Methods 2).

To examine the causes of retrieval failure, we analysed the 37 cases in which the hybrid retriever failed to rank the ground-truth variable within the top-5 candidates. For each case, the query, ground truth, and top-1 candidate were embedded using a general-domain model (MPNet; sentence-transformers/multi-qa-mpnet-base-cos-v1) and a biomedical model (PubMedBERT; neuml/pubmedbert-base-embeddings). We compared the cosine similarity between the query and the ground truth against that between the ground truth and the top-1 candidate using a two-sided Wilcoxon signed-rank test for each embedding model.

### Comparison with human researchers

The performance of Epiflow was evaluated by benchmarking it against a control group of three human researchers. This comparative group comprised two doctoral students with >3 years of epidemiological research experience and one master’s student with <1 year of experience. From the 55 reference studies, 13 were selected using simple random sampling, and the 7 studies completed by the three researchers were included in the analysis, yielding 23 HR estimates. To ensure independent validation, researchers were blinded to the results reported in the reference studies and were not permitted to share analytical approaches with one another. The intraclass correlation coefficients (ICCs) and mean absolute errors (MAEs) were calculated to quantify the agreement and error magnitude between each rater’s HR estimates (three researchers and Epiflow) and the reference HRs.

### STROBE item completion with and without HITL

To assess the effect of the HITL intervention, the same evaluation was repeated across all 55 protocols after the intervention. In this evaluation, the recommended actions generated by the Checklist Generator were provided verbatim as feedback at each pipeline stage for all 55 protocols. This standardised feedback was used to isolate the effect of the feedback mechanism from inter-researcher variability in feedback quality. To examine whether the evaluation results differed by model, each protocol was also independently assessed using two LLMs: Claude Sonnet 4.5, the backbone model of Epiflow, and GPT-5.5 as an external evaluator. The completion rate of each item was calculated as the proportion of the 55 protocols classified as Completed, and the mean completion rate was obtained by averaging the completion rates across the 12 evaluable items.

### LLM configuration

Epiflow used Claude Sonnet 4.5 (claude-sonnet-4-5-20250929), accessed via the Anthropic API, as the backbone model for all pipeline stages, with the temperature set to 0. GPT-5.5 (gpt-5.5-2026-04-23), accessed via the OpenAI API, served as an external evaluator of STROBE item completion in the generated protocols; because this model does not support the temperature parameter, it was run with the default API settings. In the ablation study, Claude Haiku 4.5 (claude-haiku-4-5-20251001) and GPT-5 (gpt-5-2025-08-07) were used as alternative backbone models. None of the models was fine-tuned, and all inference was performed between February and July 2026. Full prompts are provided in Supplementary Note 1, and model versions, knowledge cutoffs, and inference settings are listed in Supplementary Table 4.

### Statistical analysis

The R-Coder module of Epiflow was designed to generate analysis scripts using standard epidemiological libraries, including survival (v3.8.3), data.table (v1.17.8), moonBook (v0.3.1), tableone (v0.13.2), lubridate (v1.9.4), and dplyr (v1.1.4). All generated R scripts were executed in R (version 4.1.2; R Foundation for Statistical Computing, Vienna, Austria). All statistical evaluations to validate the performance of Epiflow were independently performed using R (version 4.1.2), with statistical significance defined as p < 0.05. Analytical reproducibility was assessed using the Pearson correlation coefficient (r), Bland–Altman analysis, and limits of agreement (LOA); HR differences between covariate concordance levels were compared using the Mann-Whitney U test. The ICC estimates and their 95% confidence intervals were calculated using the irr package (v0.85) based on a single-rater, absolute-agreement, two-way random-effects model [23]. The ICC values were interpreted as poor (<0.40), fair (0.40–0.59), good (0.60–0.74), and excellent (0.75–1.00) reliability [24]. To determine whether the average MAE of the human researcher group significantly differed from that of Epiflow, we analysed the paired differences across seven studies using the Wilcoxon signed-rank test after testing the normality assumption for the paired differences using the Shapiro–Wilk test (p = 0.039).

Reporting was informed by TRIPOD-LLM [25] (**Online Resource 5**). STROBE served as the evaluation framework for Epiflow-generated protocols rather than as the reporting guideline for this study.

## Results

### Validating the reproducibility of Epiflow

Epiflow completed the workflow for all 55 reference studies, generating a research protocol, a STROBE-compliant checklist, and an executable R script for each study **(Fig. 1b)**. When run without researcher feedback, a single Epiflow run required a mean of 16.8 min (range, 15.2–19.2 min) and approximately 42 LLM calls per study, based on the 47 runs with complete execution logs.

Of 408 reported HRs in publications, 102 reference categories (HR = 1.00) were excluded, yielding 306 HR estimates for the quantitative comparative analyses. Of these, 186 were classified as concordant and 120 as discordant. A strong positive Pearson correlation was observed between the Epiflow-derived and reference HRs (Pearson’s r = 0.825, p < 0.001) **(Fig. 2a; Supplementary Table 5**). The Bland–Altman analysis (reference − Epiflow) indicated mean differences of −0.058 (95% LOA −0.662 to 0.545) for the concordant and 0.002 (95% LOA −0.535 to 0.540) for the discordant groups (**Fig. 2b**). The HR differences did not differ significantly between the two groups (Mann–Whitney *U* test, p = 0.335) (**Fig. 2c**).

**Fig. 2.**
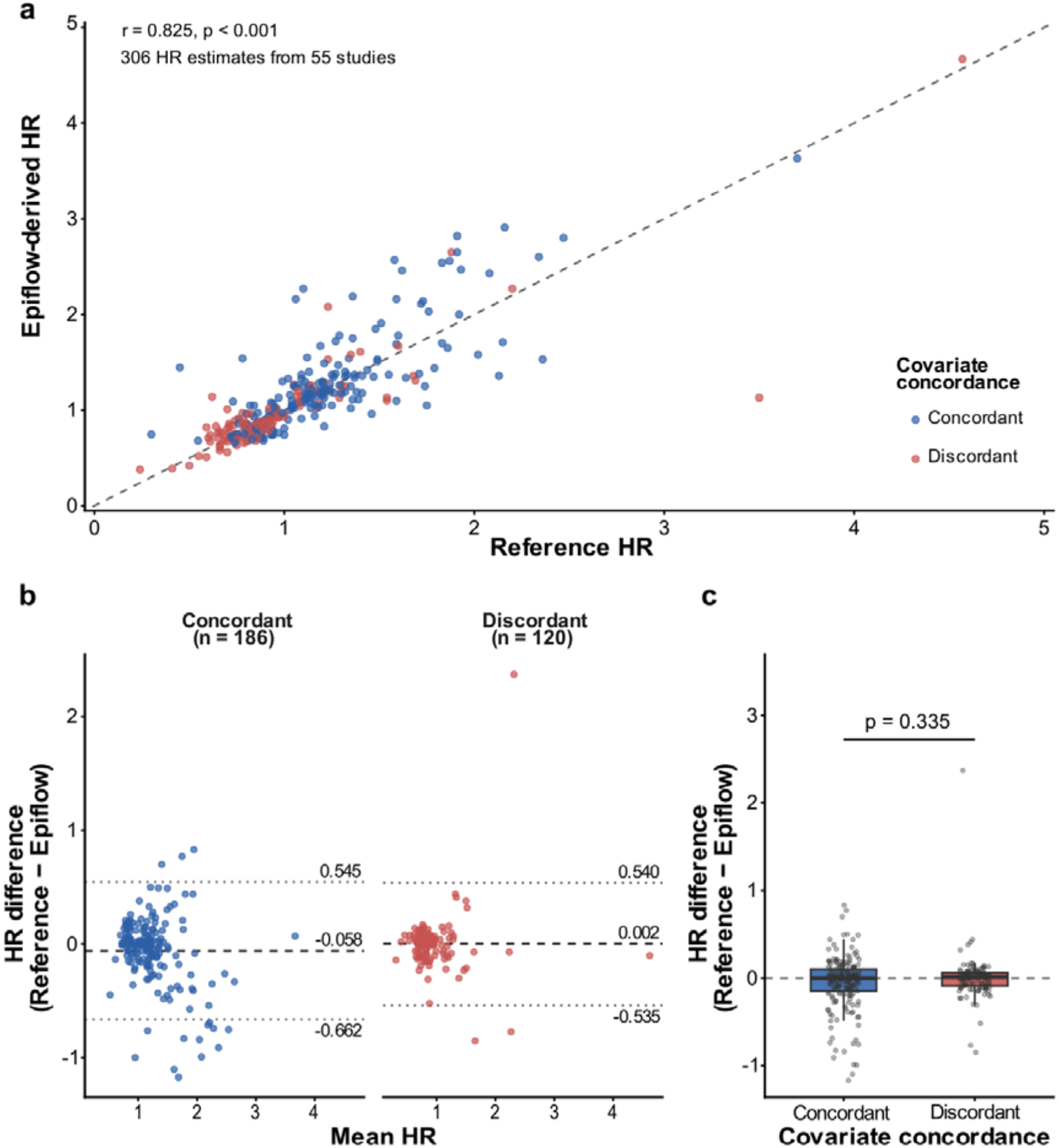
Agreement between the Epiflow-derived and reference HRs across covariate concordance levels. **(a)** Scatter plot of Epiflow-derived versus reference HRs (n = 306 HR estimates from 55 studies). Each point represents a single HR estimate, coloured by the concordance level of the covariate set adjusted in outcome models: concordant (blue) and discordant (red). The dashed line represents perfect agreement (slope = 1). Pearson correlation coefficient () and p-value are shown. **(b)** The Bland–Altman plots stratified by each covariate concordance level, showing the HR difference (Reference − Epiflow) against the mean of the two HR estimates. Sample sizes are shown in each panel header. The dashed line indicates the mean difference, and the dotted lines indicate the upper and lower 95% LOA. **(c)** Box plots comparing the HR difference (Reference − Epiflow) between the Concordant and Discordant groups. Boxes indicate the median and IQR, whiskers extend to 1.5 × IQR, and points represent individual estimates; the dashed line indicates zero difference. The p-value was calculated using the Mann–Whitney *U* test. Abbreviations: HR, hazard ratio; LOA, limits of agreement; IQR, interquartile range

We further examined whether the Epiflow-derived HRs showed patterns similar to those reported by three case studies [26–28] (**Supplementary Table 6**). In the case study on coffee intake and mortality [26], when the same covariates (age and sex) were adjusted for, the difference (reference − Epiflow) ranged from −0.13 to −0.06 (**Fig. 3a**). In the case study on time in light during winter and dementia [27], under the same covariate adjustment (age and sex), the HR difference ranged from 0.02 to 0.03 (**Fig. 3b**). By contrast, in the case study on grip strength and incident Parkinson’s disease [28], adjusting for the five covariates (age, sex, body mass index, Townsend deprivation index, and hypertension), fewer than in the reference study, the HR difference ranged from −0.30 to 0.01 (**Fig. 3c**).

**Fig. 3.**
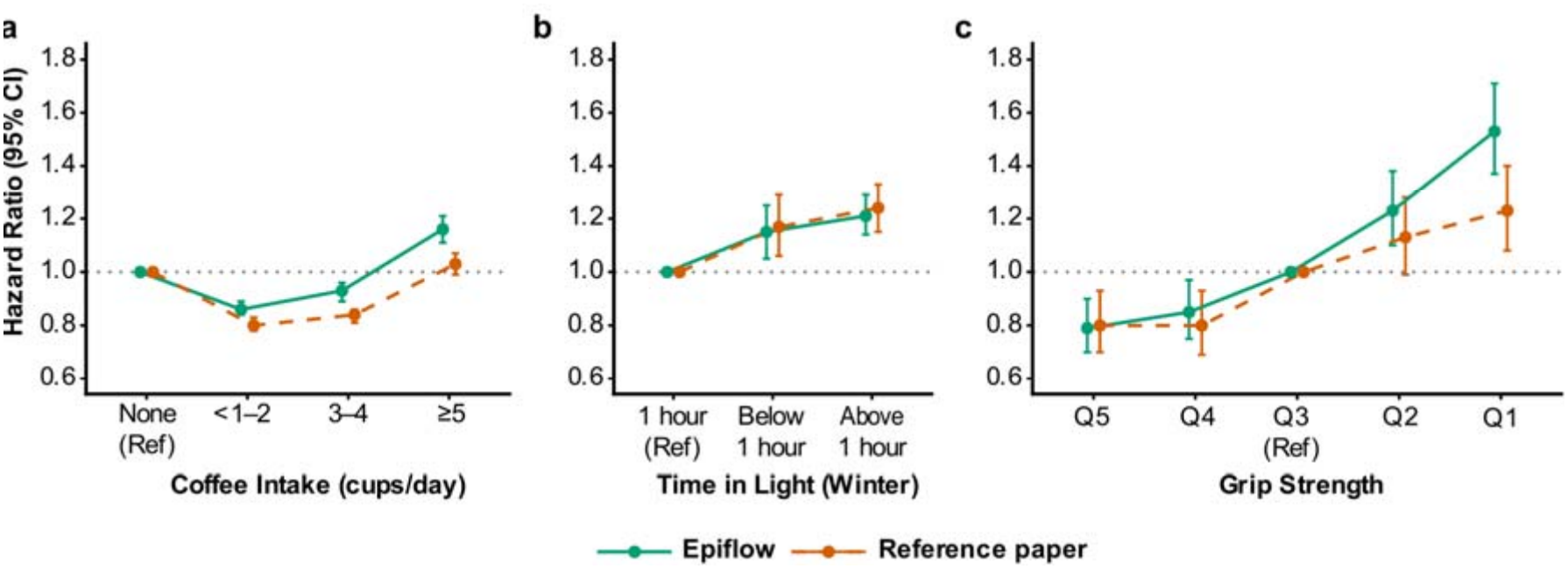
Representative case studies of HR reproducibility selected from the 55 reproduced studies. The HR estimates by Epiflow (green) are compared against those reported in the original publications (orange). Error bars represent 95% CIs. **(a)** Coffee intake and all-cause mortality. **(b)** Time spent in outdoor light during winter and dementia. **(c)** Grip strength and incident Parkinson’s disease. Abbreviations: HR, hazard ratio; CI, confidence interval

### Retrieval accuracy of the hybrid retriever

The hybrid retriever outperformed the single-mode retrievers on the 222 query–ground truth pairs across all backbone models (**Supplementary Tables 3 and 7**). Notably, the hybrid retriever powered by Claude Sonnet 4.5 achieved a top-1 accuracy of 78.8%, surpassing the retriever based on parametric knowledge (69.4%) and vector-based semantic retriever (62.6%; **Fig. 4a**), and the same pattern was observed for top-3 accuracy **(Supplementary Table 7).** We further analysed the 37 cases in which the hybrid retriever failed to rank the ground-truth variable within the top-5 candidates (**Supplementary Table 8**). The cosine similarity between the query and ground truth did not differ significantly from that between top-1 candidate and ground truth in both embedding models (Wilcoxon signed-rank test, p = 0.640 for MPNet and p = 0.546 for PubMedBERT; **Fig. 4b**). For instance, given the query ‘Myocardial Infarction (MI) ICD code’, the retriever prioritised ‘Source of report of I21 (acute myocardial infarction)’ over the ground truth, ‘Date of myocardial infarction’. Similarly, for ‘All-cause mortality’, it retrieved ‘Underlying (primary) cause of death: ICD10’ instead of ‘Date of death’ (**Supplementary Table 8**).

**Fig. 4.**
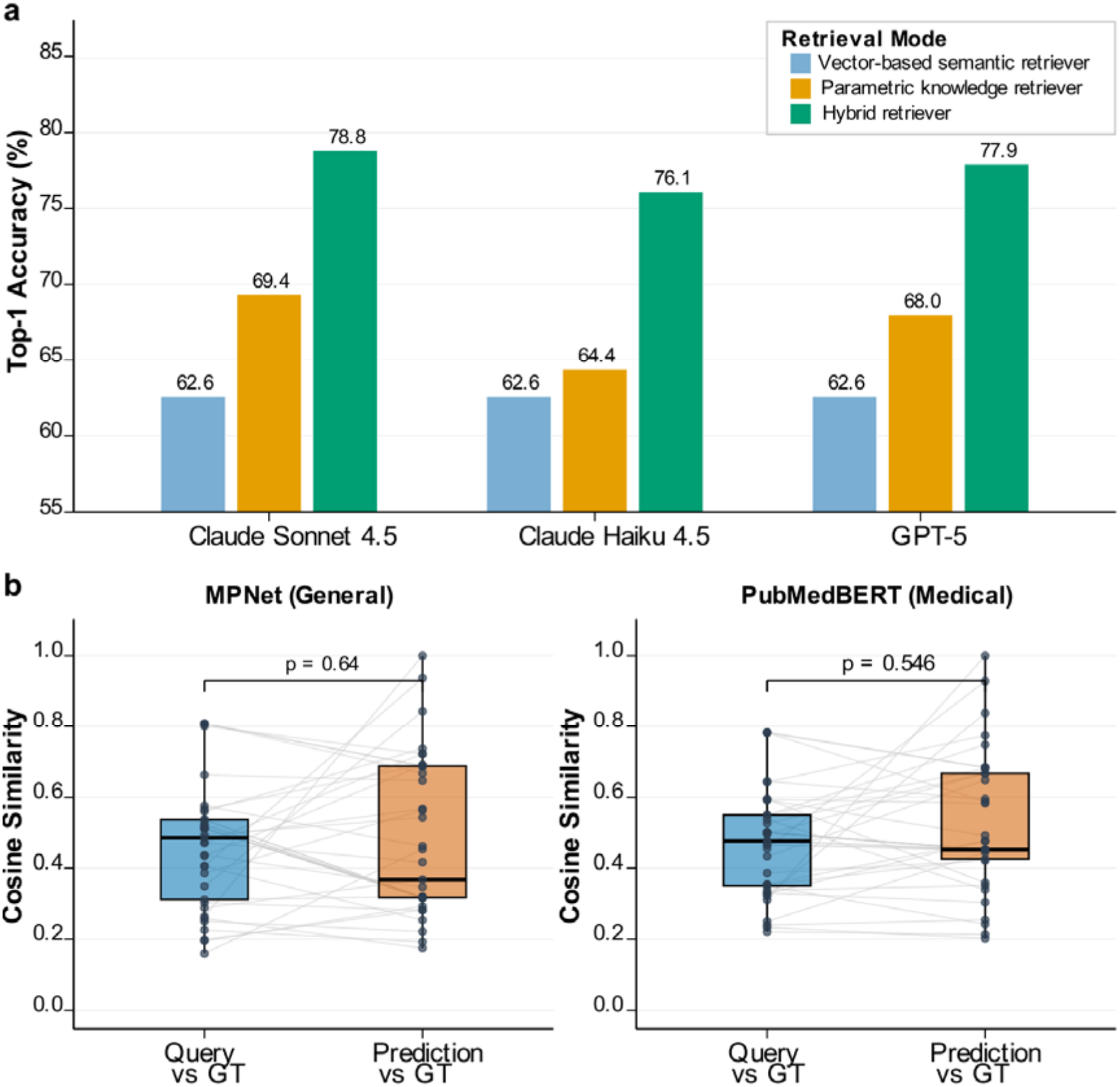
Quantitative evaluation of the hybrid retriever module. **(a)** Top 1 accuracy comparison across the retrieval modes and backbone models. Top 1 accuracy of three retrieval modes, Vector-based Semantic Retriever, Parametric Knowledge Retriever, and Hybrid Retriever, evaluated across three backbone models (Claude Sonnet 4.5, Claude Haiku 4.5, and GPT-5) using 222 query-GT pairs derived from the published cohort studies. **(b)** Semantic similarity analysis of the Hybrid Retriever failure cases. Cosine similarity between Query vs. GT and Epiflow Prediction vs. GT for failure cases of the Hybrid Retriever (Claude Sonnet 4.5), evaluated using MPNet and PubMedBERT. Each point represents an individual case, with grey lines connecting paired observations. Boxes indicate the IQR with the median shown as a horizontal line. Differences in cosine similarity were assessed using the paired Wilcoxon signed-rank test. Abbreviations: GT, Ground Truth; IQR, interquartile range; vs., versus

### Validating the reliability of the results estimated by Epiflow

Across the seven studies completed by all three researchers (23 HR estimates; **Supplementary Table 9**), the MAE of Epiflow was 0.086, comparable to those of individual human researchers (0.043–0.118) (**Fig. 5a**). No significant difference was observed between the mean MAE of the human researcher group (0.084) and that of Epiflow (0.086) (Wilcoxon signed-rank test: p = 0.540; **Fig. 5b**).

**Fig. 5.**
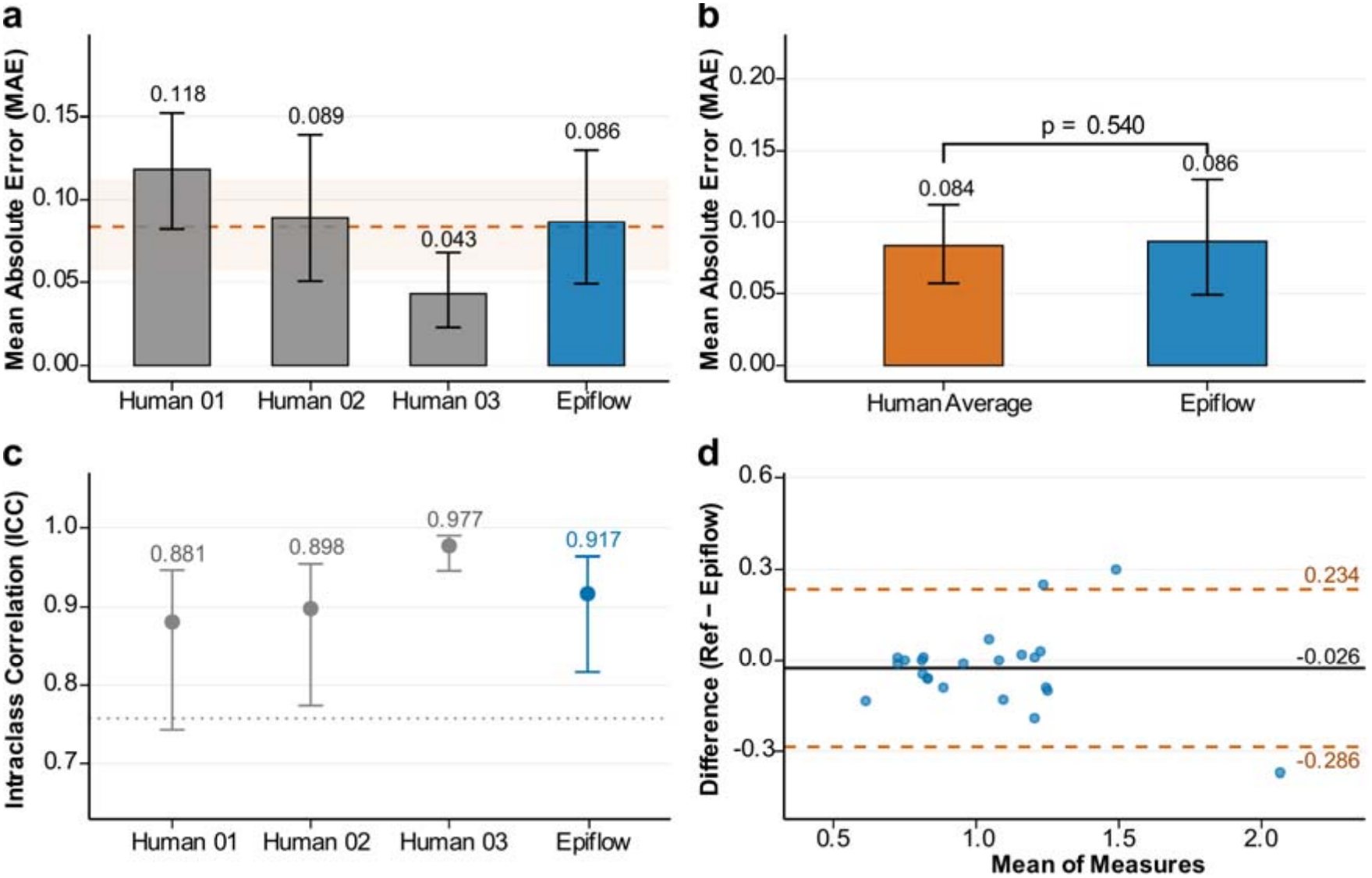
Agreement of Epiflow and human researchers with reference HRs. Three human researchers (Human 01–03) and Epiflow independently estimated HRs for seven studies completed by all three researchers out of 13 randomly selected reference studies (n = 23 HR estimates). Error bars indicate 95% CIs. **(a)** The individual MAE for each rater compared against the reference HRs. The dashed orange line represents the mean MAE of human researchers, with the shaded region representing the 95% CI. **(b)** The MAE comparison between the human researchers’ average and Epiflow. The p-value from the Wilcoxon signed-rank test comparing the two groups is shown. **(c)** The ICC between each rater’s HR estimates and reference HRs. The dotted line indicates the 0.75 threshold for excellent reliability. **(d)** The Bland–Altman plot comparing the reference paper-reported HRs and Epiflow-derived HRs, with differences calculated as reference minus Epiflow. The solid line indicates the mean difference, and the dashed lines indicate the 95% LOA. Abbreviations: HR, hazard ratio; MAE, mean absolute error; ICC, intraclass correlation coefficient; CI, confidence interval; LOA, limits of agreement

The ICC was measured to assess agreement between each rater’s HR estimates and reference values. The ICCs were 0.881, 0.898, 0.977 for the three human researchers and 0.917 for Epiflow, all point estimates exceeded the 0.75 threshold for excellent reliability [24] (**Fig. 5c**). To further assess systematic bias, the Bland–Altman analysis was performed between the reference paper-reported HRs and Epiflow-derived HRs (reference−Epiflow), yielding a mean difference of −0.026, with most observations falling within the 95% LOA (−0.286 to 0.234; **Fig. 5d**).

### STROBE item completion across the 55 Epiflow-generated protocols

Without HITL, the mean completion rates assessed by the Claude Sonnet 4.5 and GPT-5.5 evaluators were 73.6% and 49.4%, respectively (**Fig. 6a** and **Supplementary Table 10**). With HITL, the mean completion rates increased to 85.5% and 63.9%. At the item level, the largest improvement was observed for item 10 (Study Size), with increases of 87.3 and 76.4 percentage points for Claude Sonnet 4.5 and GPT-5.5, respectively. Items 2, 3, 10, and 11 showed consistent improvements across both evaluators, whereas items 6a, 7, and 8 decreased under Claude Sonnet 4.5 (**Fig. 6b**).

**Fig. 6.**
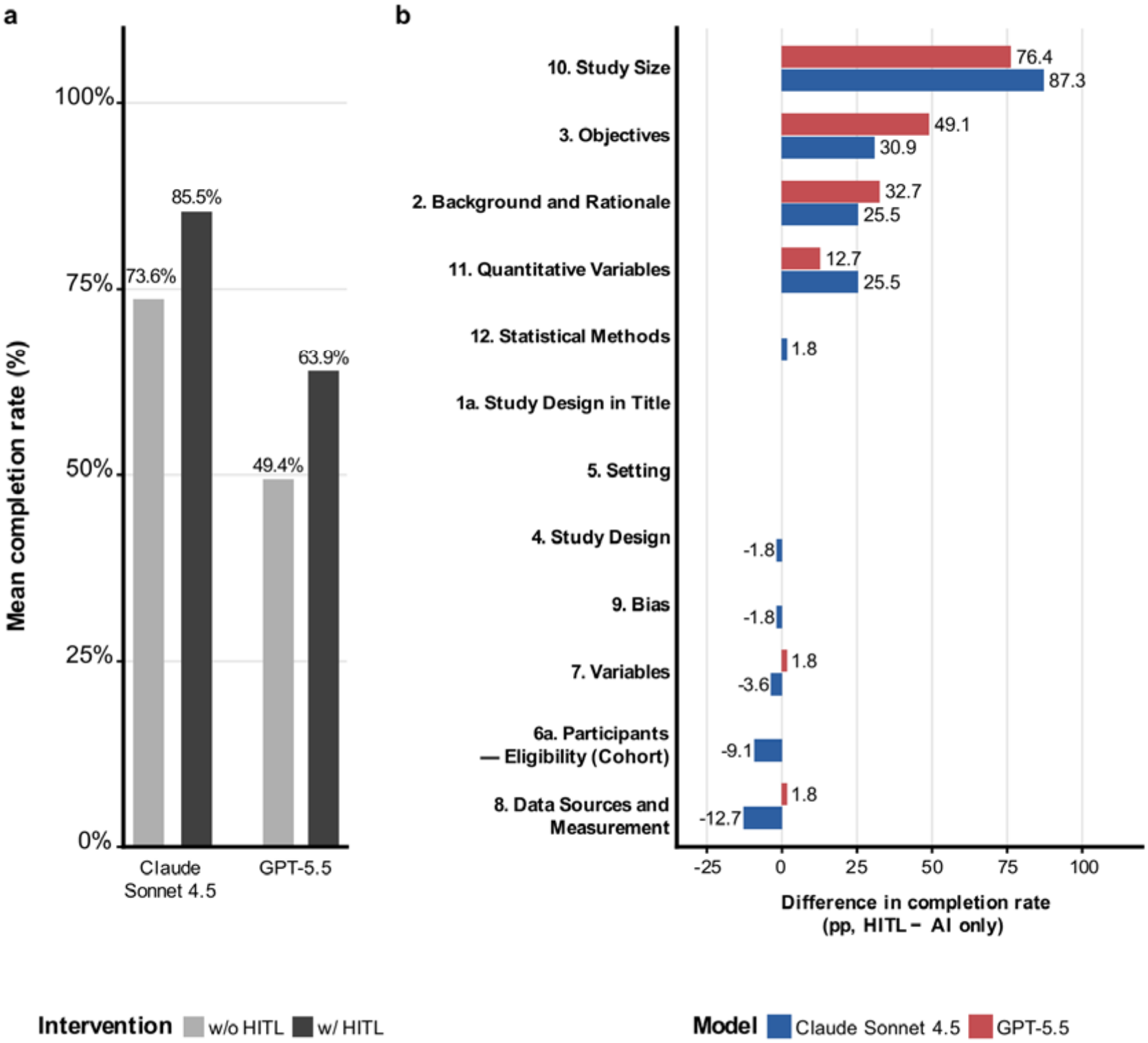
STROBE item completion of Epiflow-generated research protocols with and without HITL. The completion rate for a given item was calculated as the proportion of the 55 protocols classified as Completed for that item (see **Methods**). **(a)** The mean completion rate (%) across the 55 research protocols, grouped by evaluator model (Claude Sonnet 4.5, GPT-5.5) and by intervention condition: research protocols generated by Epiflow without HITL versus after HITL with standardised feedback. **(b)** The item-level difference in completion rate between the two conditions (HITL minus AI only), expressed in percentage points. Bars are coloured by the evaluator model. Absent bars indicate no change (0 pp). Abbreviations: HITL, human-in-the-loop; w/o HITL, without the human-in-the-loop; w/ HITL, with the human-in the-loop; AI, artificial intelligence; STROBE, Strengthening the Reporting of Observational Studies in Epidemiology; pp, percentage points

## Discussion

In this study, we developed and validated Epiflow, a human–AI collaborative agent framework that supports conventional manual workflows from study design to analysis code generation through a stepwise, STROBE-guided process with researcher review at each step. Epiflow showed strong analytical reproducibility across 55 reference studies and reliability comparable to that of human researchers. Without researcher feedback, a single Epiflow run generated a complete protocol and analysis script in under 20 min per study. Our findings suggest that Epiflow can reduce the manual burden of cohort study design and analysis while maintaining researcher oversight over key methodological decisions.

Conventional lexical approaches such as TF-IDF or BM25 [29] suffer from lexical gaps that dense retrieval can mitigate [22]; by combining dense retrieval with LLM-based re-ranking, the hybrid retriever outperformed both single-mode retrievers across all backbone models. Such retrieve-then-rerank pipelines have shown robust performance, even in out-of-domain settings [22, 30]. Consistent with this approach, the hybrid retriever narrows the thousands of UKB metadata fields to five research context-aligned candidates for researcher confirmation, which can reduce the time-intensive task of manual variable selection in large-scale cohort studies. The failure-case analysis showed that the cosine similarity between the query and ground truth was comparable to that between the ground truth and top-1 candidate. This suggests that these unrecovered cases may be primarily attributable to the ambiguity of UKB variable names and their short descriptions.

Under both evaluators, the mean completion rate increased with HITL feedback. Gains were observed for items 2, 3, 10, and 11, which require information that researchers must state explicitly, such as the study rationale, specific objectives, sample size considerations, and the handling of quantitative variables. HITL feedback appears to have prompted Epiflow to supply this information. When evaluating the same set of Epiflow-generated protocols, Claude Sonnet 4.5 assigned a higher mean completion rate than GPT-5.5. Because all 55 protocols were generated using Claude Sonnet 4.5 as the backbone model of Epiflow, this overall gap likely indicates self-preference bias, a tendency for LLMs to assign higher evaluations to the outputs they generated, either through self-recognition [31] or through familiarity with lower perplexity text of their own generated style [32]. This self-preference pattern has also been observed in dialogue evaluation or text summarisation tasks [33, 34]. Evaluator differences were also evident at the item level: items 6a and 8 decreased under Claude Sonnet 4.5 but remained unchanged or slightly increased under GPT-5.5, suggesting that item-level judgements can vary by evaluator. Collectively, the output of the Checklist Generator should be interpreted as actionable guidance for researchers to improve protocol quality rather than an absolute measure of compliance.

A fundamental structural challenge in the reproducibility of a cohort study is the absence of operational definitions for key variables, which often rely on conventions rather than on established documents [35]. The absence of a comprehensive reporting of operational definitions has also been reported as the most common inhibitor of study reproduction [36]. Notably, operational definitions are often determined by specific research objectives and clinical contexts, making their specification across thousands of variables in large-scale cohort datasets labour-intensive and expertise-driven. Epiflow addresses these challenges by enabling human researchers to specify operational definitions for key variables through the HITL mechanism and generating analysis code aligned with those definitions. In this way, Epiflow serves as an AI copilot that supports and augments the research workflow, rather than replacing human researchers.

Despite the favourable results, this study has several limitations. We evaluated Epiflow primarily on output accuracy, including HR agreement, variable retrieval accuracy, and STROBE item completion. However, process-level measures of human–AI collaboration, such as the frequency of researcher modifications to the generated R scripts and the time researchers spent reviewing outputs, were not systematically recorded. Furthermore, the HITL condition relied on standardised feedback derived from the Claude Sonnet 4.5 evaluator rather than free-form researcher feedback, which may have inflated the improvement, although the independent GPT-5.5 evaluator also showed improvement. The benefits of human–AI collaboration in real-world use therefore remain to be established through prospective user studies. In addition, only 7 of the 55 studies, those completed by all three researchers, were included in the human researcher comparison, which may limit the statistical power and generalisability. These results should therefore be considered exploratory in nature. Moreover, to keep runtime short and the candidate lists manageable for researcher review in the command-line interface, the retrieval pipeline used fixed candidate sizes **(see Hybrid retriever)**. Because epidemiological analyses often require more than five variables to define multifactorial exposures, outcomes, and confounders, this limit may have excluded clinically relevant variables, and the re-ranker’s performance remains bounded by the initial retrieval quality [30]. Adaptive candidate sizes could mitigate this constraint. Finally, because the reference studies were published within the training period of the LLMs, model memorisation may have contributed to variable selection, although HRs were computed from the actual UKB data.

Although Epiflow was developed for UKB, its architecture could be extended to other cohorts and EHR databases by constructing a metadata index for each data source. In addition, self-debugging mechanisms for generated R scripts under researcher oversight could further reduce the manual burden on researchers. Furthermore, a multi-agent architecture where specialised agents iteratively debate and refine outputs could improve the overall output quality [37]. The automated workflow could also be broadened from associational to causal analyses, such as propensity score matching or Mendelian randomisation.

## Conclusion

Epiflow reproduced published hazard ratios from UK Biobank studies with accuracy comparable to that of human researchers, while keeping researchers involved at each step through HITL review. As an AI copilot, Epiflow may reduce the manual burden of cohort studies by automating repetitive tasks such as variable retrieval and code generation, while leaving key methodological decisions to researchers.

## Supporting information

Online Resource 1: Epiflow Prompts

Online Resource 2: Supplementary Methods

Online Resource 3: Supplementary Tables

Online Resource 4: Supplementary Figures

Online Resource 5: TRIPOD-LLM Checklist

## Statements and declarations

### Competing interests

The authors declare no competing interests.

### Funding

This research was supported by the Basic Science Research Program through the National Research Foundation of Korea (NRF), funded by the Ministry of Education (RS-2023-00245412) and the Ministry of Science, ICT and Future Planning (RS-2023-00212830, RS-2026-25469076, and RS-2026-25488937). It was also supported by the Korea Health Technology R&D Project through the Korea Health Industry Development Institute (KHIDI), funded by the Ministry of Health and Welfare, Republic of Korea (RS-2024-00407544 and RS-2025-02310331). Additionally, this work was supported by the new faculty research fund of Ajou University School of Medicine.

### Ethics approval

UK Biobank has approval from the North West Multi-centre Research Ethics Committee as a Research Tissue Bank (ref. 21/NW/0157). This research was conducted using the UK Biobank Resource under Application Number 99573.

### Consent to participate and consent to publish

All UK Biobank participants provided written informed consent at recruitment. Consent for publication is not applicable.

### Data availability

The data that support the findings of this study are available from UK Biobank, but restrictions apply to the availability of these data, which were used under license for the current study (Application Number 99573), and so are not publicly available. Data are available to researchers upon application directly to UK Biobank (https://www.ukbiobank.ac.uk/), subject to their standard access approval process.

### Code availability

The code underlying this study is available on GitHub at https://github.com/timothy0922/Epiflow.

### Author contributions

J.L. and Y.C.L. designed the methodology and conducted the investigation. J.L. generated and executed the R scripts for the reproducibility analysis, correcting execution errors only. J.L. and J.H.B. constructed the retrieval benchmark dataset, with discrepancies resolved by Y.C.L., and J.L., J.H.B., and Y.C.L. assigned covariate concordance levels. M.H., J.H.B., and C.K. reviewed the software. G.H.L., S.H.C., and J.H.B. served as the human researchers in the comparison with Epiflow. Y.C.L. and S.K.C. conceived the study and administered the project. All authors contributed to writing, reviewed the paper critically for important intellectual content, and approved the final version for publication.

### AI use disclosure

LLMs are integral components of the Epiflow system; their versions, settings, and use are described in Methods (**see LLM configuration**) and Supplementary Table 4. During manuscript preparation, the authors used Claude (Anthropic), accessed between May and October 2026, to assist with language editing and revision of the text. The authors reviewed and edited all AI-assisted content and take full responsibility for the content of this publication.

### Clinical trial number

Not applicable

## Notes

### Competing Interest Statement

The authors have declared no competing interest.

### Author Declarations

The North West Multi-centre Research Ethics Committee (National Health Service, United Kingdom) gave ethical approval for this work as part of the UK Biobank Research Tissue Bank approval (REC reference 21/NW/0157). All UK Biobank participants provided written informed consent. This research was conducted using the UK Biobank Resource under application number [99573].

### Summary of Updates

Author affiliations were updated and the author order was corrected. No changes were made to the scientific content.

