## Supplementary material for "Epiflow: Human–Artificial Intelligence Collaboration for Observational Study Design and Analysis": Online Resource 2: Supplementary Methods

**Corresponding authors:** Sung Kweon Cho, Department of Pharmacology, Ajou University School of Medicine, Suwon, Republic of Korea (wontan2000@gmail.com); Yeong Chan Lee, Department of Physiology, Ajou University School of Medicine, Suwon, Republic of Korea (ycl@ajou.ac.kr)

### Index


Supplementary Methods 1. Semantic search in the hybrid retriever..........................................3

Supplementary Methods 2. Capped Recall@k.............................................................................. 3

### Supplementary Methods

#### Supplementary Methods 1. Semantic search in the hybrid retriever

Let $q$ denote a keyword derived from the PECO analysis, and $M = \{m_1, m_2, \ldots., m_n\}$ denote the complete set of UKB metadata fields. Both $q$ and each field description $m_i$ were mapped into a 4096-dimensional vector space using SFR-Embedding-Mistral, a pre-trained dense encoder $\phi$:

$$v_q = \phi(q) \in R^{4096}, v_{m_i} = \phi(m_i) \in R^{4096}$$

All vectors were normalised to unit length using L2 normalisation:

$$\hat{v}_q = \frac{\phi(q)}{\|\phi(q)\|_2} \in R^{4096}, \hat{v}_{m_i} = \frac{\phi(m_i)}{\|\phi(m_i)\|_2} \in R^{4096}$$

The semantic similarity between the keyword and each metadata field was computed as the inner product of the normalised vectors, which is equivalent to cosine similarity:

$$Score(q, m_i) = \hat{v}_q \cdot \hat{v}_{m_i} = \cos(\theta)$$

The normalised metadata vectors were stored in a flat inner-product index built with the FAISS library (version 1.12.0), and the top-K candidates with the highest similarity scores were retrieved by exhaustive nearest-neighbour search ($K = 15$ for confounders and $10$ for the other PECO elements). For keyword embedding, the task instruction “Given a web search query, retrieve relevant passages that answer the query” was prepended to each query; the exact prompt string is available in the code repository.

Epiflow provides variables relevant to research context by reordering the list of candidate variables and extracting the top-5 variables.

#### Supplementary Methods 2. Capped Recall@k

Retrieval performance in the ablation study was assessed using capped Recall@k:

$$Capped\ Recall@k = \frac{1}{|Q|} \sum_{i=1}^{|Q|} \frac{\left|\max_{k}(A_i) \cap A_i^*\right|}{\min(k,\ |A_i^*|)}$$

where $Q$ is the set of queries, $A_i$ is the set of top-k variables retrieved for the $i$-th query, $\max\limits_{k}(A_i)$ denotes its top-$k$ variables, and $A_i^*$ is the set of ground-truth variables for the $i$-th query. Because each query in the benchmark dataset had a single ground truth ($|A_i^*| = 1$), this metric is equivalent to top-k accuracy.
