## Supplementary figures and images for "Epiflow: Human–Artificial Intelligence Collaboration for Observational Study Design and Analysis"

### Online Resource 4: Supplementary Figures

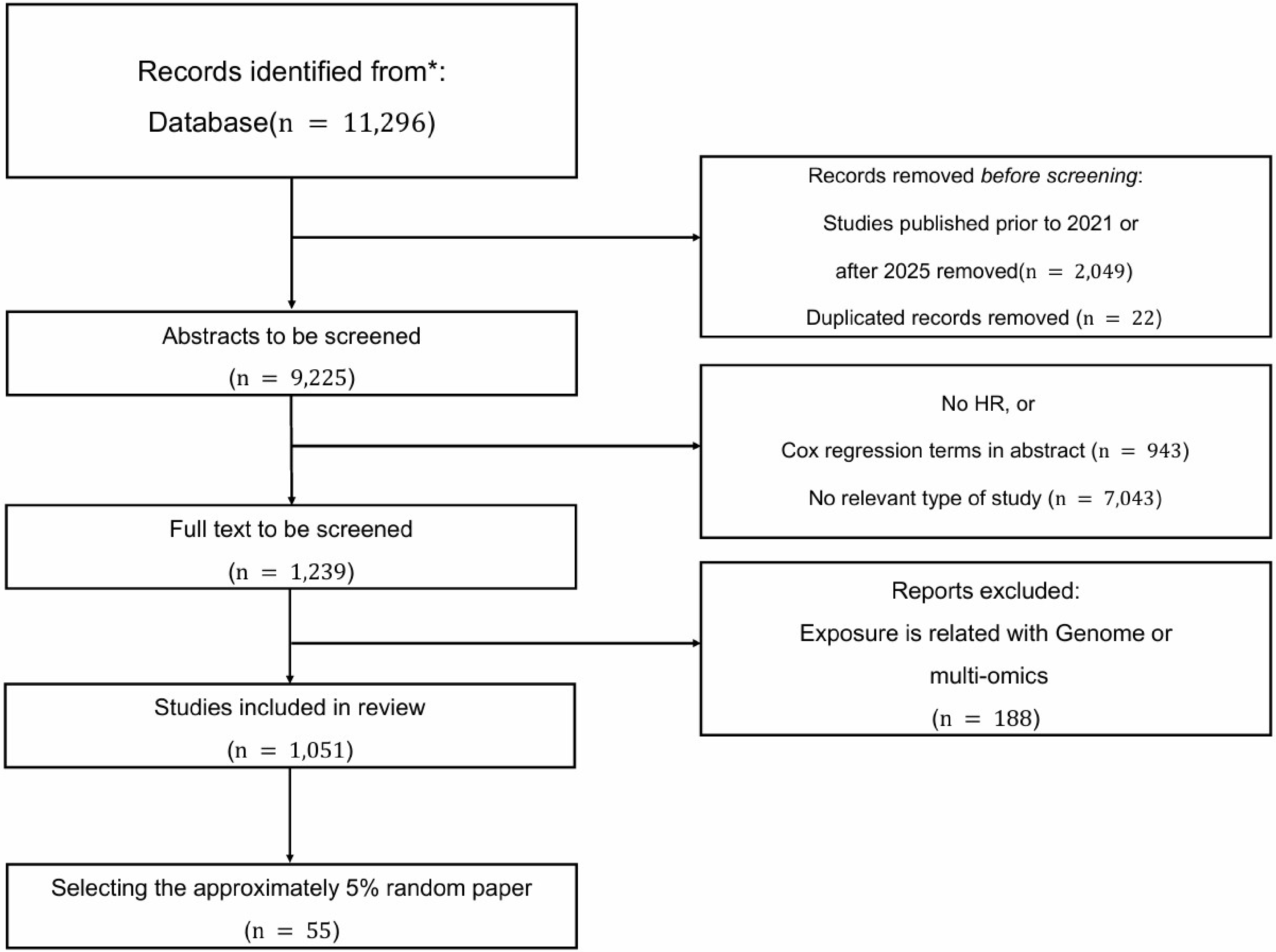

Records identified from*:
Database(n = 11,296)
Records removed before screening:
Studies published prior to 2021 or
after 2025 removed(n = 2,049)
Duplicated records removed (n = 22)
Abstracts to be screened
(n = 9,225)
No HR, or
Cox regression terms in abstract (n = 943)
No relevant type of study (n = 7,043)
Full text to be screened
(n = 1,239)
Reports excluded:
Exposure is related with Genome or
multi-omics
(n = 188)
Studies included in review
(n = 1,051)
Selecting the approximately 5% random paper
(n = 55)
