## Supplementary material for "Epiflow: Human–Artificial Intelligence Collaboration for Observational Study Design and Analysis": Online Resource 5: TRIPOD-LLM Checklist

**Corresponding authors:** Sung Kweon Cho (wontan2000@gmail.com); Yeong Chan Lee (ycl@ajou.ac.kr)


*Checklist items follow Gallifant et al., Nat Med 2025;31:60–69 (https://doi.org/10.1038/s41591-024-03425-5). Applicable research designs: E (LLM evaluation), M (LLM methods), H (evaluation in healthcare settings); applicable LLM tasks: IR (information retrieval), DG (document generation), C (classification). Locations refer to manuscript sections and Online Resources. Abbreviations: D, de novo LLM development; OF, outcome forecasting; QA, long-form question answering; SS, summarisation and simplification; MT, machine translation.*

| Section / Topic | Item | Checklist item | Design / Task | Location in manuscript |
| --- | --- | --- | --- | --- |
| **Title** | 1 | Identify the study as developing, fine-tuning, and/or evaluating the performance of an LLM, specifying the task, the target population, and the outcome to be predicted. | All / All | Title page; Abstract (Purpose, Methods) |
| **Abstract** | 2 | See TRIPOD-LLM for Abstracts. | All / All | Abstract (structured: Purpose, Methods, Results, Conclusions) |
| **Introduction – Background** | 3a | Explain the healthcare context / use case and rationale for developing or evaluating the LLM, including references to existing approaches and models. | All / All | Introduction, paragraphs 1–3 |
| | 3b | Describe the target population and the intended use of the LLM in the context of the care pathway, including its intended users. | E, H / All | Introduction, final paragraph (intended users: epidemiological researchers conducting cohort studies) |
| **Introduction – Objectives** | 4 | Specify the study objectives, including whether the study describes the initial development, fine-tuning, or validation of an LLM (or multiple stages). | All / All | Introduction, final paragraph |
| **Methods – Data** | 5a | Describe the sources of data separately for the training, tuning, and/or evaluation datasets and the rationale for using these data. | All / All | Methods – Hybrid retriever (UKB metadata); Reproducibility across 55 published studies; Retrieval accuracy. No training or tuning data were used (pre-trained LLMs without fine-tuning; Methods – LLM configuration) |
| | 5b | Describe the relevant data points and provide a quantitative and qualitative description of their distribution and other relevant descriptors of the dataset. | All / All | Methods – Retrieval accuracy (222 query–ground truth pairs from 20 studies); Online Resource 3, Supplementary Tables 3 and 5 |
| | 5c | Specifically state the date of the oldest and newest item of text used in the development process and in the evaluation datasets. | All / All | Evaluation data: UKB studies published 2021–2025 (Methods – Reproducibility across 55 published studies). LLM training data: knowledge cut-offs in Online Resource 3, Supplementary Table 4 |
| | 5d | Describe any data pre-processing and quality checking. | All / All | Methods – Hybrid retriever; Online Resource 2, Supplementary Methods 1 (embedding, L2 normalisation, merging and deduplication of candidates) |
| | 5e | Describe how missing and imbalanced data were handled and provide reasons for omitting any data. | All / All | Results – Validating the reproducibility of Epiflow (reference categories excluded; run time based on 47 runs with complete logs); Methods – Comparison with human researchers (7 of 13 studies completed by all researchers) |
| **Methods – Analytical methods** | 6a | Report the LLM name, version, and last date of training. | All / All | Methods – LLM configuration; Online Resource 3, Supplementary Table 4 |

| Section / Topic | Item | Checklist item | Design / Task | Location in manuscript |
| --- | --- | --- | --- | --- |
| | 6b | Report details of LLM development process, such as architecture, training, fine-tuning procedures, and alignment strategy. | M, D / All | Not applicable: existing LLMs were used without fine-tuning (Methods – LLM configuration) |
| | 6c | Report details of how text was generated using the LLM, including any prompt engineering and inference settings. | M, D, E / All | Methods – LLM configuration (temperature, API settings); Online Resource 1, Supplementary Note 1 (full prompts) |
| | 6d | Specify the initial and post-processed output of the LLM. | All / All | Methods – overview and Checklist Generator; Online Resource 1, Supplementary Note 1 (structured JSON output schemas) |
| | 6e | Provide details and rationale for any classification and, if applicable, how the probabilities were determined and thresholds identified. | All / C, OF | Methods – Checklist Generator (Completed / In Progress / Missing); Online Resource 1, Supplementary Note 2 |
| **Methods – LLM output** | 7a | Include metrics that capture the quality of generative outputs, such as consistency, relevance, and accuracy, compared to gold standards. | All / QA, IR, DG, SS, MT | Methods – Retrieval accuracy (top-1/top-3 accuracy); Reproducibility (Pearson r, Bland–Altman); Comparison with human researchers (MAE, ICC); STROBE item completion (completion rate); Statistical analysis |
| | 7b | Report the outcome metrics’ relevance to downstream task at deployment time and, where applicable, correlation of metric to human evaluation of the text. | E, H / All | Discussion (retrieval and HITL paragraphs). Correlation with human evaluation of generated text was not assessed (Discussion – limitations) |
| | 7c | Clearly define the outcome, how the LLM predictions were calculated, the date of inference for closed-source LLMs, and evaluation metrics. | E, H / All | Methods – Statistical analysis; Online Resource 2, Supplementary Methods 2; dates of inference in Methods – LLM configuration |
| | 7d | If outcome assessment requires subjective interpretation, describe the qualifications of the assessors, instructions provided, demographics, and inter-assessor agreement. | All / All | Methods – Reproducibility across 55 published studies (concordance assigned independently by three authors, disagreements resolved by discussion); Methods – Comparison with human researchers (assessor experience). Inter-assessor agreement for concordance: not reported |
| | 7e | Specify how performance was compared to other LLMs, humans, and other benchmarks or standards. | All / All | Methods – Retrieval accuracy (three retrieval modes, three LLMs); Comparison with human researchers; STROBE item completion (two evaluator LLMs) |
| **Methods – Annotation** | 8a | If annotation was done, report how text was labelled, including specific annotation guidelines with examples. | All / All | Methods – Retrieval accuracy (definitions of query, ground truth, and context; independent mapping procedure); Online Resource 3, Supplementary Table 3 |
| | 8b | If annotation was done, report how many annotators labelled the dataset(s), the proportion annotated by more than one annotator, and the inter-annotator agreement. | All / All | Benchmark ground truth: independently mapped by two authors, with discrepancies resolved by a third author (Methods – Retrieval accuracy); inter-annotator agreement was not calculated. Covariate concordance: assigned independently by three authors, with disagreements resolved by discussion (Methods – Reproducibility across 55 published studies) |
| | 8c | If annotation was done, provide information on the background and experience of the annotators. | All / All | Statements and declarations – Author contributions (benchmark construction by J.L. and J.H.B., discrepancies resolved by Y.C.L.; concordance assigned by J.L., J.H.B., and Y.C.L.) |
| **Methods – Prompting** | 9a | If research involved prompting LLMs, provide details on the processes used during prompt design, curation, and selection. | All / All | Methods – overview (step-specific structured prompts); Online Resource 1, Supplementary Note 1. The iterative prompt design process was not described |

| Section / Topic | Item | Checklist item | Design / Task | Location in manuscript |
| --- | --- | --- | --- | --- |
| | 9b | If research involved prompting LLMs, report what data were used to develop the prompts. | All / All | Not reported |
| **Methods – Summarisation** | 10 | Describe any preprocessing of the data before summarisation. | All / SS | Not applicable |
| **Methods – Instruction tuning / alignment** | 11 | If instruction tuning/alignment strategies were used, report the instructions, data, and interface used for evaluation, and characteristics of the evaluating populations. | M, D / All | Not applicable |
| **Methods – Compute** | 12 | Report compute, or proxies thereof, required to carry out methods. | M, D, E / All | Results – Validating the reproducibility of Epiflow (mean run time and number of LLM calls per study); Online Resource 3, Supplementary Table 4 (local GPU for embedding) |
| **Methods – Ethical approval** | 13 | Name the institutional research board or ethics committee that approved the study and describe participant informed consent or waiver. | All / All | Statements and declarations – Ethics approval; Consent to participate |
| **Open science** | 14a | Give the source of funding and the role of the funders for the present study. | All / All | Statements and declarations – Funding |
| | 14b | Declare any conflicts of interest and financial disclosures for all authors. | All / All | Statements and declarations – Competing interests |
| | 14c | Indicate where the study protocol can be accessed or state that a protocol was not prepared. | H / All | No study protocol was prepared |
| | 14d | Provide registration information for the study or state that the study was not registered. | H / All | The study was not registered |
| | 14e | Provide details of the availability of the study data. | All / All | Statements and declarations – Data availability |
| | 14f | Provide details of the availability of the code to reproduce the study results. | All / All | Statements and declarations – Code availability |
| **Public involvement** | 15 | Provide details of any patient and public involvement or state no involvement. | H / All | No patients or members of the public were involved in the design, conduct, reporting, interpretation, or dissemination of this study |
| **Results – Participants** | 16a | When using patient/EHR data, describe the flow of text/EHR/patient data through the study. | E, H / All | Online Resource 4, Supplementary Fig. 1; Results – Validating the reproducibility of Epiflow (408 reported HRs → 306 HR estimates) |
| | 16b | When using patient/EHR data, report the characteristics overall and for each data source or setting, including key dates, characteristics, and sample size. | E, H / All | Online Resource 3, Supplementary Tables 5 and 9 |
| | 16c | For LLM evaluation that includes clinical outcomes, compare the distribution of important clinical variables between development and evaluation data. | E, H / All | Not applicable: no development/evaluation split (no model training) |
| | 16d | When using patient/EHR data, specify the number of participants and outcome events in each analysis. | E, H / All | Results (306 HR estimates; 222 query–ground truth pairs; 23 HR estimates; 55 protocols). Participant and event counts per reproduced study: not reported |
| **Results – Performance** | 17 | Report LLM performance according to pre-specified metrics and/or human evaluation. | All / All | Results; Figs. 2–6; Online Resource 3, Supplementary Tables 5–10 |

| Section / Topic | Item | Checklist item | Design / Task | Location in manuscript |
| --- | --- | --- | --- | --- |
| **Results – LLM updating** | 18 | If applicable, report the results from any LLM updating. | All / All | Not applicable |
| **Discussion – Interpretation** | 19a | Give an overall interpretation of the main results, including issues of fairness in the context of the objectives and previous studies. | All / All | Discussion, paragraphs 1–4. Fairness was not assessed |
| **Discussion – Limitations** | 19b | Discuss any limitations of the study and their effects on any biases, statistical uncertainty, and generalisability. | All / All | Discussion – limitations paragraph |
| **Discussion – Usability of the LLM in context** | 19c | Describe any known challenges in using data for the specified task and domain context. | E, H / All | Discussion (operational definitions paragraph; limitations on UKB variable naming and model memorisation) |
| | 19d | Define the intended use for the implementation under evaluation, including intended input, end-user, and level of autonomy/human oversight. | E, H / All | Introduction, final paragraph; Methods – overview (researcher confirmation at each step); Discussion (AI copilot) |
| | 19e | If applicable, describe how poor quality or unavailable input data should be assessed and handled when implementing the LLM. | E, H / All | Methods – Reproducibility across 55 published studies (covariates unavailable in UKB classified as Discordant) |
| | 19f | If applicable, specify whether users will be required to interact in the handling of the input data or use of the LLM, and what level of expertise is required. | E, H / All | Methods – overview (researcher review and confirmation required before each step) |
| | 19g | Discuss any next steps for future research, with a specific view to applicability and generalisability of the LLM. | All / All | Discussion, final paragraph |
